# Sex-dependent right ventricular resilience across the hemodynamic landscape of pulmonary hypertension

**DOI:** 10.64898/2026.12.11.26370288

**Authors:** Aleksandra Babicheva, Jamie Forschmiedt, Kyle Rudser, Thenappan Thenappan

**Affiliations:** The Hormel Institute, University of Minnesota, Austin, MN, USA; Lillehei Heart Institute, School of Medicine, University of Minnesota, Minneapolis, MN, USA; Division of Biostatistics & Health Data Science, University of Minnesota, Minneapolis, MN, USA; Cardiovascular Division, Department of Medicine, University of Minnesota, Minneapolis, MN, USA

## Abstract

Right ventricular (RV) adaptation is a major determinant of outcomes in pulmonary hypertension (PH), yet substantial variability in RV function exists among patients with similar pulmonary vascular disease severity. Women with PH generally exhibit better RV function and survival than men, but the relationship between sex, pulmonary vascular load, and RV adaptation remains incompletely understood. We investigated whether biological sex modifies RV adaptation to pulmonary vascular load using an integrated hemodynamic framework incorporating pulmonary vascular resistance (PVR) and cardiac index (CI). We analyzed 867 adults with PH enrolled in the Minnesota PH Repository. Hemodynamic data from right heart catheterization were used to characterize PVR in Wood Units (WU). RV function was assessed by systemic flow as reflected by cardiac index (CI; n=863), tricuspid annular plane systolic excursion (TAPSE; n=460) and RV fractional area change (RVFAC; n=223). Patients were mapped within a CI-PVR hemodynamic landscape and categorized into flow-driven (patients with CI≥3.0 L/min/m² and PVR<3 WU), resistance-driven (patients with PVR≥3 WU) or intermediate (the remaining patients) physiological states. Sex-specific associations between PVR and RV function were evaluated using age-adjusted linear regression. The cohort was predominantly female (64.0%) with a mean±SD age of 61.2±14.3 years. Despite similar mean pulmonary artery pressures, females exhibited higher mean PVR than males (8.2±5.7 vs. 6.2±3.6 WU), whereas males demonstrated higher mean CI (2.4±0.7 vs. 2.2±0.7 L/min/m²). Most patients exhibited resistance-driven physiology (86.4%) while 4.6% patients were assigned flow-driven zone and 8.5% patients represented intermediate PH phenotype (0.5% patients had missing CI values). Higher PVR was associated with progressive RV dysfunction; however, the magnitude of the association for males was 68% greater compared to females: -0.062cm (95% CI: -0.08, -0.043) versus -0.037cm (-0.046, -0.028; P-interaction=0.018). Similarly, a one-unit higher PVR corresponded to a -0.102 L/min/m² (-0.117, -0.088) difference in CI among males versus -0.076 L/min/m² (-0.084, -0.068) among females (P-interaction=0.002). RVFAC analyses demonstrated concordant trends, with females maintaining higher RVFAC across higher pulmonary vascular load on average. Compared with resistance-driven physiology, flow-driven physiology was associated with significantly higher TAPSE among females (0.479 cm; 95% CI 0.248, 0.709) and males (0.466 cm; 0.034, 0.899). These findings identify sex as a major determinant of RV resilience and highlight the importance of integrating pulmonary vascular load and flow when assessing RV adaptation in PH.

## INTRODUCTION

Pulmonary hypertension (PH) is a progressive cardiopulmonary disorder characterized by abnormal increases in pulmonary vascular load that ultimately challenge right ventricular (RV) function (1, 2). Although PH is traditionally defined and classified using hemodynamic measurements such as mean pulmonary arterial pressure (mPAP), pulmonary vascular resistance (PVR), and cardiac output (CO), clinical outcomes are determined less by these measurements alone than by the ability of the RV to adapt to increasing afterload (3, 4). Indeed, patients with similar pulmonary vascular hemodynamics frequently exhibit markedly different degrees of RV dysfunction and clinical progression, suggesting the existence of unrecognized heterogeneity in RV adaptation capacity (5–7).

Despite major advances in pulmonary vasodilator therapies, RV failure remains the principal cause of death across PH subtypes (2, 8, 9). Progressive RV maladaptation is characterized by chamber dilation, contractile dysfunction, impaired RV-PA coupling, and declining CO. However, RV afterload is not a uniform physiological stimulus. Pulmonary vascular burden may arise from different combinations of elevated resistance, increased flow, and impaired vascular compliance (2, 10, 11). These distinct hemodynamic mechanisms are often considered independently in clinical practice, yet their integrated influence on RV adaptation remains poorly understood. As a result, current clinical frameworks may oversimplify the complex physiological states through which the patients progress during disease evolution.

A growing body of evidence suggests that biological sex is a major modifier of PH pathobiology (12). Across multiple PH subtypes, females are disproportionately affected, particularly in pulmonary arterial hypertension (Group 1 PH), yet often demonstrate superior RV function and improved survival compared with males despite similar or even greater pulmonary vascular load. This so-called “sex paradox” implies that sex-related biological factors influence the efficiency of RV adaptation to afterload (12–14). However, most prior studies have focused on sex differences in pulmonary vascular disease severity or survival outcomes rather than examining how sex modifies the relationship between pulmonary vascular load and RV functional performance.

A major limitation of existing approaches is the reliance on isolated hemodynamic variables to characterize disease severity. Because RV performance is fundamentally load-dependent, evaluating RV function without considering the broader hemodynamic context may obscure important adaptation patterns. We reasoned that RV adaptation may be more accurately represented as a multidimensional physiological landscape defined by the interaction between PVR and systemic flow rather than by individual measurements alone. Such a framework has the potential to define distinct regions of physiological adaptation and identify biological modifiers of RV reserve that are not apparent using conventional metrics.

These questions are particularly relevant in heterogeneous PH populations, where similar pulmonary pressures may arise from fundamentally different physiological mechanisms. Whether biological sex influences RV adaptation similarly across diverse PH etiologies and hemodynamic profiles remains largely unknown. Identifying such differences could provide important insight into the mechanisms underlying RV resilience and failure in PH.

In the present study, we analyzed a large de-identified clinical cohort of 1,373 patients at the University of Minnesota spanning World Health Organization (WHO) PH Groups 1-5 using invasive hemodynamic measurements and echocardiographic assessments of RV function. We first characterized patient distribution within a hemodynamic adaptation landscape defined by the relationship between PVR and cardiac index (CI). We then tested the hypothesis that biological sex modifies RV adaptation trajectories across this landscape by evaluating and comparing sex-specific associations between PVR and RV function as measured by tricuspid annular plane systolic excursion (TAPSE), CI, and RV fractional area change (RVFAC). Finally, we examined whether distinct hemodynamic profiles within this landscape demonstrate differential RV reserve using the same measures of RV performance. We also examined these associations within the subgroup of patients in WHO Group 3 which has the worst survival rates among PH subgroups (15–17). We performed an additional exploratory analysis in all female patients to evaluate the association between PVR and RV function outcomes by age-based menopausal status.

By shifting from isolated hemodynamic measurements to a state-space framework of cardiopulmonary adaptation, this study aims to provide a more mechanistic understanding of RV reserve in PH. Defining how biological sex shapes adaptation trajectories across the hemodynamic landscape may improve physiological phenotyping, refine risk stratification, and establish a foundation for precision approaches to RV failure in pulmonary vascular disease.

## METHODS

### Study Population

We performed a retrospective analysis of a de-identified clinical dataset in the Minnesota PH Repository comprising 1,373 patients who underwent clinically indicated right-heart catheterization (RHC) and echocardiographic evaluation. The Minnesota PH Repository is approved by the University of Minnesota Institutional Review Board. Patients spanning World Health Organization (WHO) PH Groups 1-5 were eligible for inclusion. To focus on adult patients with hemodynamically confirmed PH, individuals younger than 18 years of age and those without PH, defined as mean pulmonary arterial pressure (mPAP)<20 mmHg, were excluded. Additional exclusions included patients with missing hemodynamic data required for PVR calculation (mPAP, pulmonary capillary wedge pressure [PCWP], or CO); patients with high-output physiology, defined as CI>4.0 L/min/m² or CO>8 L/min in the setting of PVR<3 WU; patients with prior lung transplantation; patients lacking assignment to a recognized WHO PH group; and patients missing all measures of RV function. The final analytic cohort consisted of patients with complete invasive hemodynamic data, with nested subcohorts consisting of patients with measurements of TAPSE, CI, and RVFAC available. The Group 3 analytic cohort consisted of the subset of the full analytic cohort with assignment to only WHO Group 3.

### Clinical Characteristics

Demographic and clinical variables were extracted from the registry database. Variables included age at PH diagnosis, sex, race and ethnicity, body mass index (BMI), WHO functional class, and PH diagnostic classification. For participants in WHO Group 3, specific etiologies were summarized. Clinical characteristics were summarized for the overall cohort and by sex.

### Echocardiographic Data

Echocardiographic measurements were obtained from clinically performed transthoracic echocardiograms temporally associated with invasive hemodynamic assessment. TAPSE, RVFAC, tissue Doppler-derived tricuspid annular systolic velocity (S′), and qualitative assessments of RV dysfunction were extracted from clinical reports and structured databases when available. When necessary, unit inconsistencies identified during data quality review were corrected according to standard echocardiographic reporting conventions (e.g., TAPSE values recorded in millimeters were converted to centimeters). RV dysfunction severity was categorized according to clinical echocardiographic interpretation.

### Hemodynamic Data

Invasive hemodynamic measurements were obtained from RHC. Variables included mPAP, PCWP, right atrial pressure, CO, and CI. PVR was calculated using standard methodology: PVR = (*mPAP* − *PCWP*)/*CO* and expressed in WU. Hemodynamic variables underwent systematic quality review to identify physiologically implausible values and potential data-entry errors. Extreme observations were evaluated individually using available clinical and echocardiographic information to distinguish true physiological outliers from recording artifacts. To facilitate interpretation of the hemodynamic adaptation landscape, patients were classified into adaptation states based on the combined behavior of systemic flow and pulmonary vascular load. Flow-dominant physiology was defined as CI≥3.0 L/min/m² and PVR<3 WU, reflecting preserved or augmented flow despite relatively low PVR. Resistance-dominant physiology was defined as PVR≥3 WU, consistent with increased RV afterload attributable primarily to pulmonary vascular remodeling. Remaining patients were categorized as intermediate/mixed physiology.

### RV Function Assessment

The primary measure of RV systolic function was TAPSE. TAPSE was selected because of its widespread clinical availability, prognostic significance in PH, and ability to reflect longitudinal RV contractile performance. RVFAC served as an independent validation metric of RV systolic function. Additional echocardiographic indices, including S′ velocity and qualitative RV dysfunction assessments, were used descriptively when available. To evaluate RV adaptation to pulmonary vascular load, relationships between PVR and RV functional measures were examined across the cohort. Particular emphasis was placed on determining whether biological sex modified RV functional responses to increasing PVR and whether RV function differed across adaptation states identified within CI-PVR space.

### Statistical Analysis

Demographic, clinical, echocardiographic, hemodynamic, and RV function measures were descriptively summarized as mean (SD) for continuous variables and n (%) for categorical variables. To evaluate sex-specific RV adaptation, linear regression models were used to assess the relationship between PVR and RV functional measures (TAPSE, CI, and RVFAC). TAPSE was specified as the primary outcome measure. Interaction terms between sex and PVR were included to determine whether biological sex modified the relationship between PVR and RV performance. Analyses of all outcomes were adjusted for age at the diagnosis. Analyses of RVFAC were additionally adjusted for BMI to account for potential confounding related to obesity-associated alterations in CO and pulmonary hemodynamics.

The significance of the interaction between sex and PVR was assessed for each outcome using a Wald test. Analyses of all three outcomes were repeated in the subset of patients with WHO Group 3 PH. Differences in TAPSE across flow-driven, resistance-driven, and intermediate adaptation states were evaluated by sex using a linear regression model adjusted for age at diagnosis. The significance of the interaction between sex and adaptation state was assessed using a Wald test. Mean TAPSE levels with 95% confidence interval within each adaptation phenotype were estimated by sex using unadjusted linear regression and displayed graphically.

An additional exploratory analysis was performed in female patients to evaluate the association between PVR and RV function outcomes by menopausal status. As menopausal status was not directly collected in this dataset, age at diagnosis was used as a proxy to define menopausal categories (premenopausal: <45 years, transitional: 45–55 years, and postmenopausal: >55 years). This relationship was evaluated for each RV function measure using linear regression with terms for PVR, menopausal status, and the PVR-menopausal status interaction. Models were fit with and without adjustment for continuous age at diagnosis. Analyses of RVFAC were additionally adjusted for BMI. Wald tests were used to evaluate the significance of the PVR-menopausal status interaction.

Robust variance estimation was used in all analyses for confidence intervals and p-values. Statistical significance was defined as a two-sided p-value <0.05. All analyses were performed using R version 4.5.2 (R Foundation for Statistical Computing, Vienna, Austria).

## RESULTS

### Study Population and Hemodynamic Characteristics

Among 1,373 patients screened from the Minnesota PH Repository, 506 were excluded because of missing hemodynamic variables, absence of PH, high-output physiology, prior lung transplantation, missing WHO classification, or incomplete outcome data, yielding a final analytic cohort of 867 patients (**Fig. 1A**). Complete PVR and CI data were available in 863 patients, TAPSE measurements in 460 patients, and RVFAC measurements in 223 patients.

**Figure 1.**
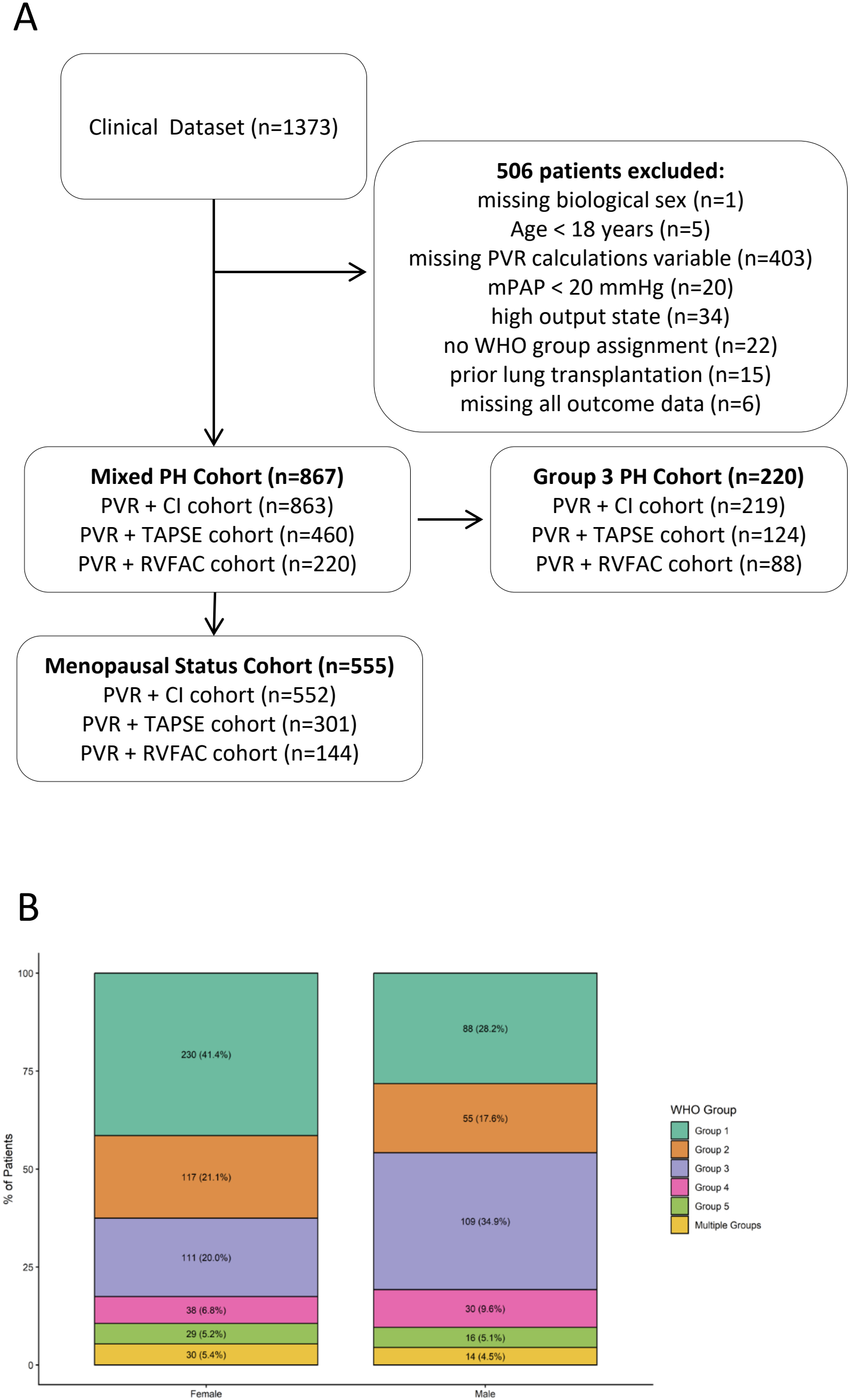
Cohort characterization. **A:** Flow diagram illustrating identification of participants from the PH registry and application of inclusion and exclusion criteria to derive the final analytic cohort. Eligible participants were adults (≥18 years) with PH defined by mean mPAP≥20 mmHg, available PVR measurements, absence of prior lung transplantation, physiologically plausible hemodynamic values, and available assessment of at least one RV functional outcome (CI, TAPSE, or RVFAC). **B:** The patients were categorized by the single assigned WHO Group (1–5) or two or more assigned WHO Groups (Multiple Groups) and stratified by sex.

The cohort was predominantly female (555/867, 64.0%), with a mean age of 61.2±14.3 years (**Table 1**). Females and males were similar in age (60.5±14.8 vs. 62.3±13.4 years) and BMI (31.6±9.2 vs. 31.0±8.2 kg/m²). Most patients had advanced symptoms, with 69.7% classified as WHO functional class III and an additional 7.5% classified as class IV, indicating a population with moderate-to-severe disease.

**Table 1.**
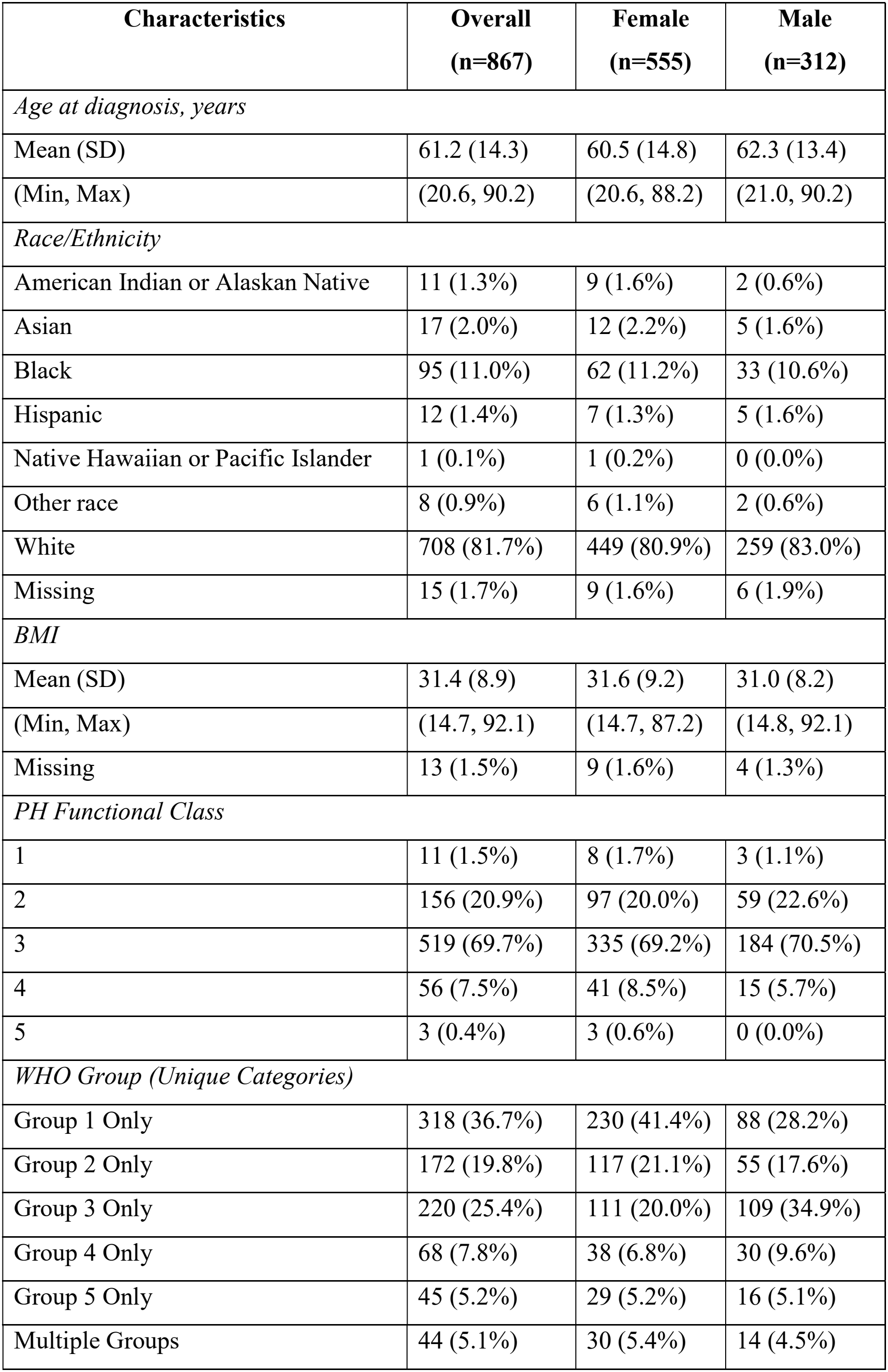
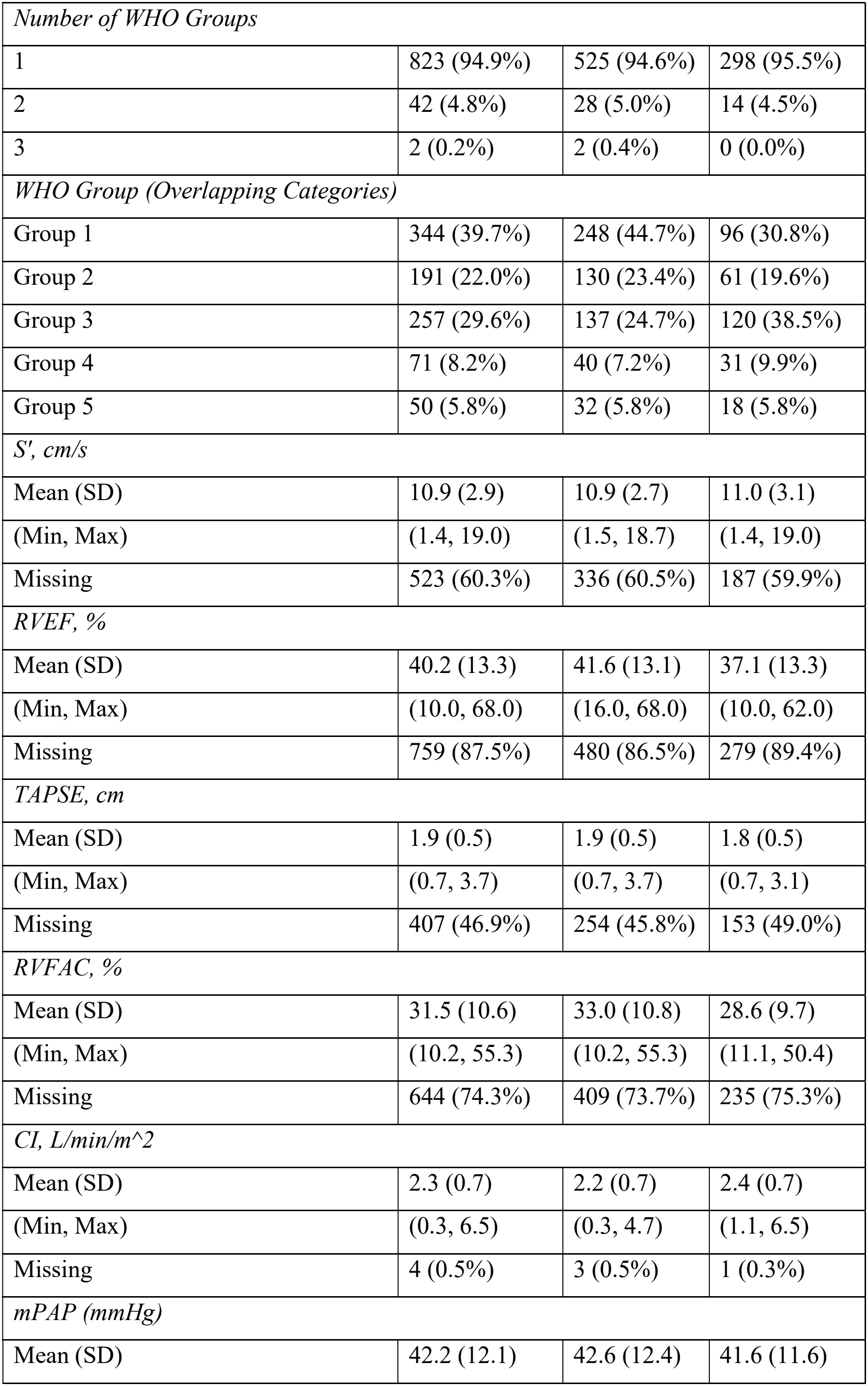
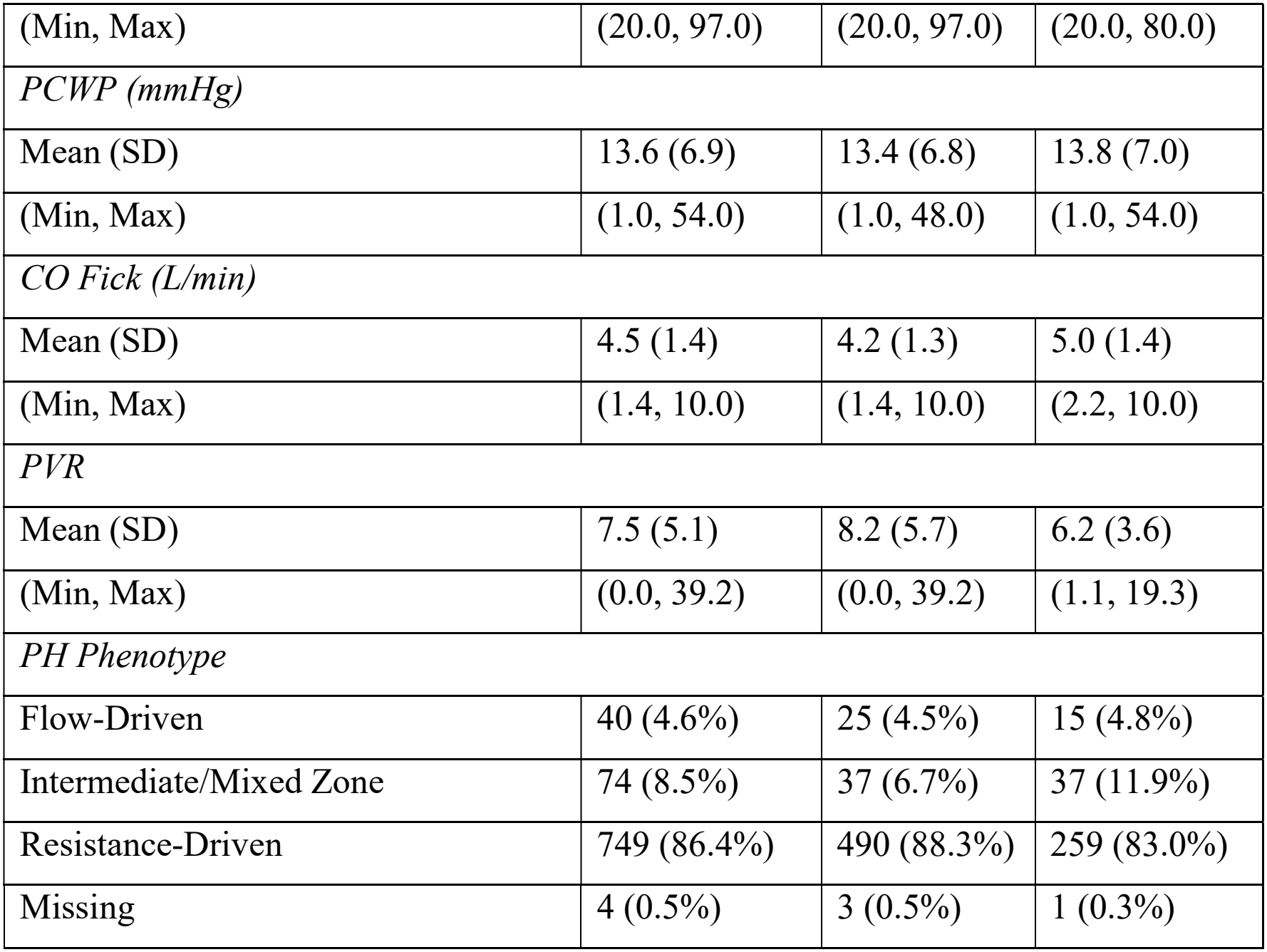
The mixed cohort characteristics.

The cohort encompassed a broad spectrum of PH etiologies. WHO Group 1 PH was the most common diagnosis (36.7%), followed by Group 3 PH (25.4%) and Group 2 PH (19.8%). Notably, important sex differences in disease distribution were observed (**Fig. 1B**). Females were more frequently classified as Group 1 PH than males (41.4% vs. 28.2%), whereas males were substantially more likely to have Group 3 PH (34.9% vs. 20.0%). Thus, sex differences in PH phenotype occurred within the context of comparable demographic characteristics, highlighting the need to examine whether biological sex influences physiological adaptation beyond disease classification.

RHC demonstrated a cohort with substantial pulmonary vascular disease (**Fig. 2A-D**). Mean mPAP was 42.2±12.1 mmHg, mean PCWP was 13.6±6.9 mmHg, CO was 4.5±1.4 L/min, CI was 2.3±0.7 L/min/m², and PVR was 7.5±5.1 WU (**Table 1**). Despite similar mPAP values between sexes (42.6±12.4 vs. 41.6±11.6 mmHg), females exhibited markedly higher PVR than males (8.2±5.7 vs. 6.2±3.6 WU). In contrast, males maintained higher CO (5.0±1.4 vs. 4.2±1.3 L/min) and CI (2.4±0.7 vs. 2.2±0.7 L/min/m²).

**Figure 2.**
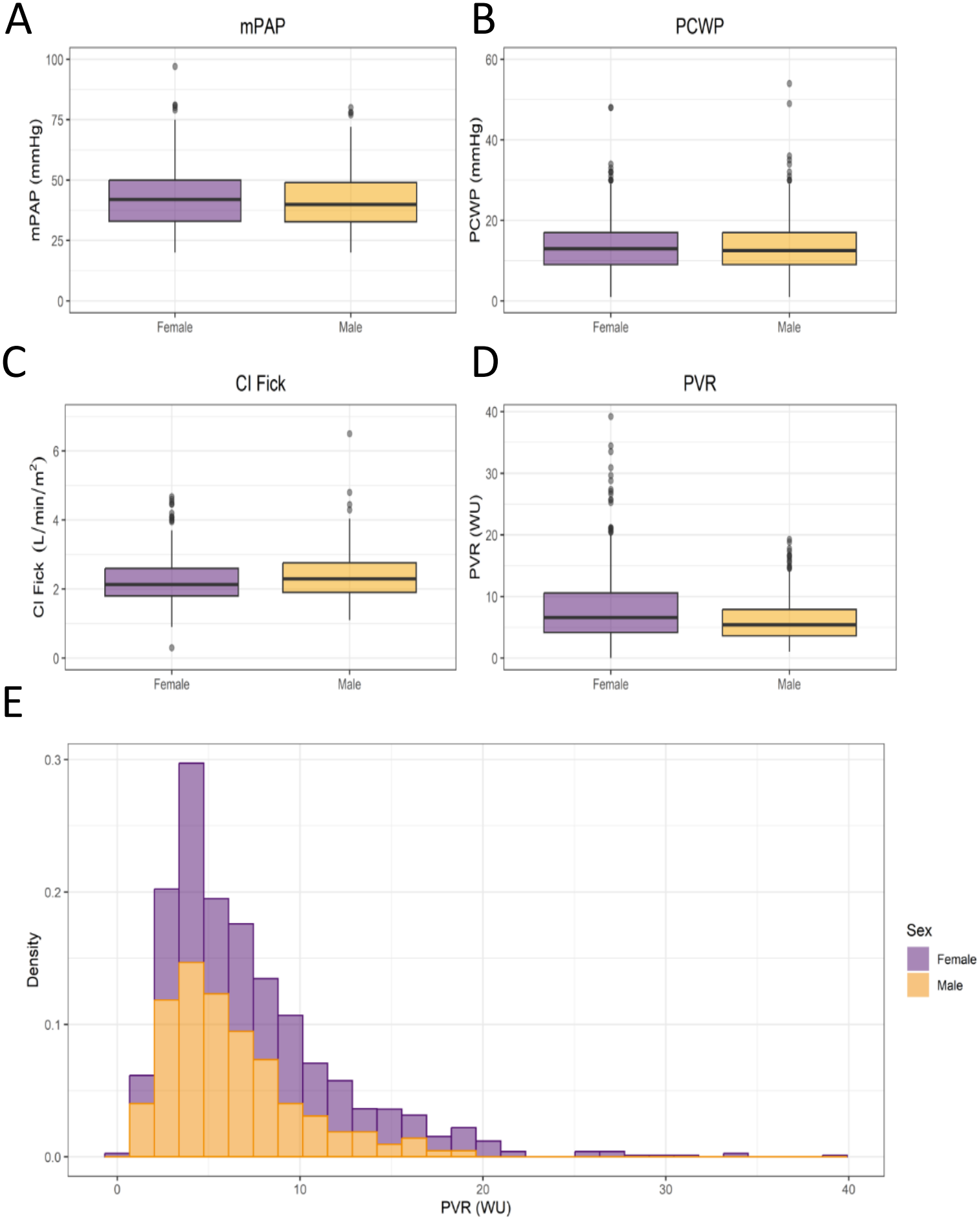
Sex differences in hemodynamic characteristics. **A-D:** Box plots showing the median and IQR of key hemodynamic variables including mPAP (A), PCWP (B), CI (C), and PVR (D) according to sex. **E:** Histogram showing the distribution of PVR among female and male participants in the analytic cohort. PVR demonstrated a right-skewed distribution in both sexes, with most participants exhibiting values between 2 and 10 WU and a smaller proportion exhibiting markedly elevated resistance.

The distribution of PVR further highlighted this paradox. PVR demonstrated a right-skewed distribution in both sexes; however, the upper tail extended substantially farther among females, reaching 39.2 WU compared with 19.3 WU in males (**Fig. 2E**). Thus, women were disproportionately represented among patients with the most severe pulmonary vascular disease. Nevertheless, as shown in subsequent analyses, greater pulmonary vascular burden in women was not accompanied by proportionally greater impairment in RV function, suggesting sex-specific differences in the relationship between pulmonary vascular loading and RV adaptation.

### The CI-PVR Landscape Reveals Heterogeneity in Hemodynamic Adaptation

The CI-PVR landscape revealed substantial heterogeneity among patients with similar PVR (**Fig. 3A**). Individuals with nearly identical PVR values frequently exhibited markedly different levels of CI, indicating preservation of forward flow in some patients and substantial circulatory impairment in others despite comparable pulmonary vascular burden. These observations suggest that PVR alone incompletely characterizes disease severity and that adaptation to pulmonary vascular load varies considerably across individuals.

**Figure 3.**
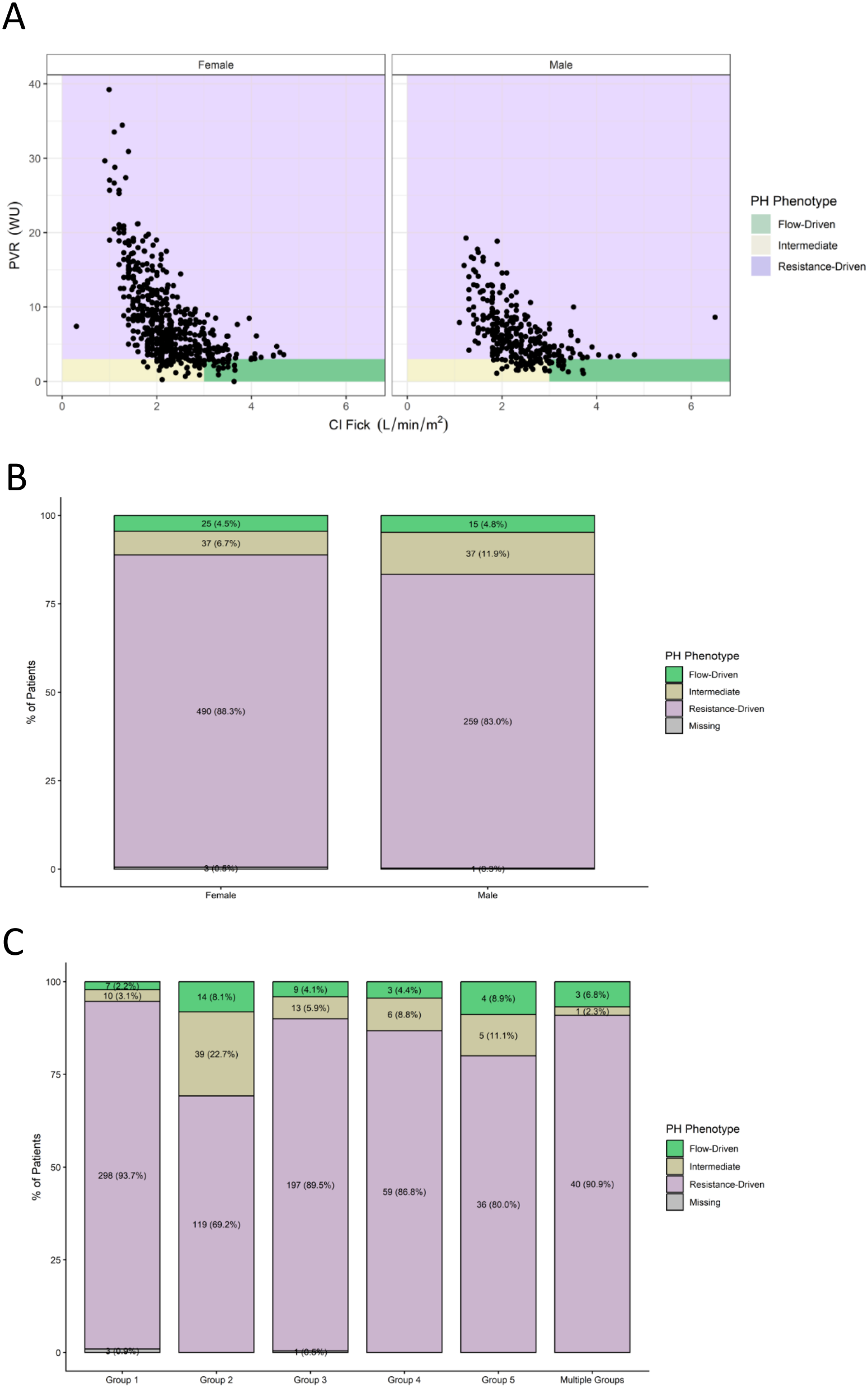
Distribution of hemodynamic adaptation phenotypes. **A:** Distribution of PH phenotypes classified according to the hemodynamic adaptation framework. Flow-driven PH was defined as PVR<3 WU and CI≥3.0 L/min/m²; resistance-driven PH was defined as PVR≥3 WU; and intermediate phenotype included all remaining participants. Bars represent the proportion of participants within each phenotype category. **B:** Proportion of female and male participants classified as flow-driven, intermediate, or resistance-driven PH phenotypes. Phenotypes were defined using PVR and CI thresholds above. **C:** Distribution of flow-driven, intermediate, and resistance-driven phenotypes across WHO PH classifications. Participants were categorized according to underlying PH etiology. Percentages represent the relative contribution of each hemodynamic phenotype within each WHO group.

Across the cohort, the majority of patients occupied regions characterized by elevated PVR and reduced flow. Overall, 749 patients (86.4%) demonstrated resistance-driven physiology, whereas only 40 patients (4.6%) demonstrated flow-driven physiology. An additional 74 patients (8.5%) were classified as intermediate or mixed physiology. Resistance-driven physiology was more common among females than males (88.3% vs. 83.0%), whereas males were more frequently represented within intermediate states (11.9% vs. 6.7%) (**Fig. 3B**).

When examined by WHO classification, resistance-driven physiology predominated across nearly all PH groups, accounting for 93.7% of Group 1 PH, 89.5% of Group 3 PH, 86.8% of Group 4 PH, and 90.9% of patients with multiple PH classifications (**Fig. 3C**). Group 2 PH demonstrated the greatest heterogeneity, with only 69.2% classified as resistance-driven and nearly one-quarter occupying intermediate physiological states.

### Sex Modifies RV Adaptation to Pulmonary Vascular Load

We next examined whether biological sex influenced the relationship between pulmonary vascular load and RV function. Across the cohort, higher PVR was associated with progressive deterioration in RV systolic performance. However, the magnitude of this decline differed significantly between females and males.

Among patients with available TAPSE measurements, higher PVR was associated with lower TAPSE in both sexes (**Fig. 4A**, **Table 2**). Visual inspection of the data demonstrated a steeper decline among males, a finding confirmed in age-adjusted regression models. Each 1-WU higher PVR was associated with 0.062-cm lower TAPSE among males (95% CI, −0.08 to −0.043), compared with 0.037-cm lower among females (95% CI, −0.046 to −0.028), yielding a significant sex-by-PVR interaction (P-interaction=0.018).

**Figure 4.**
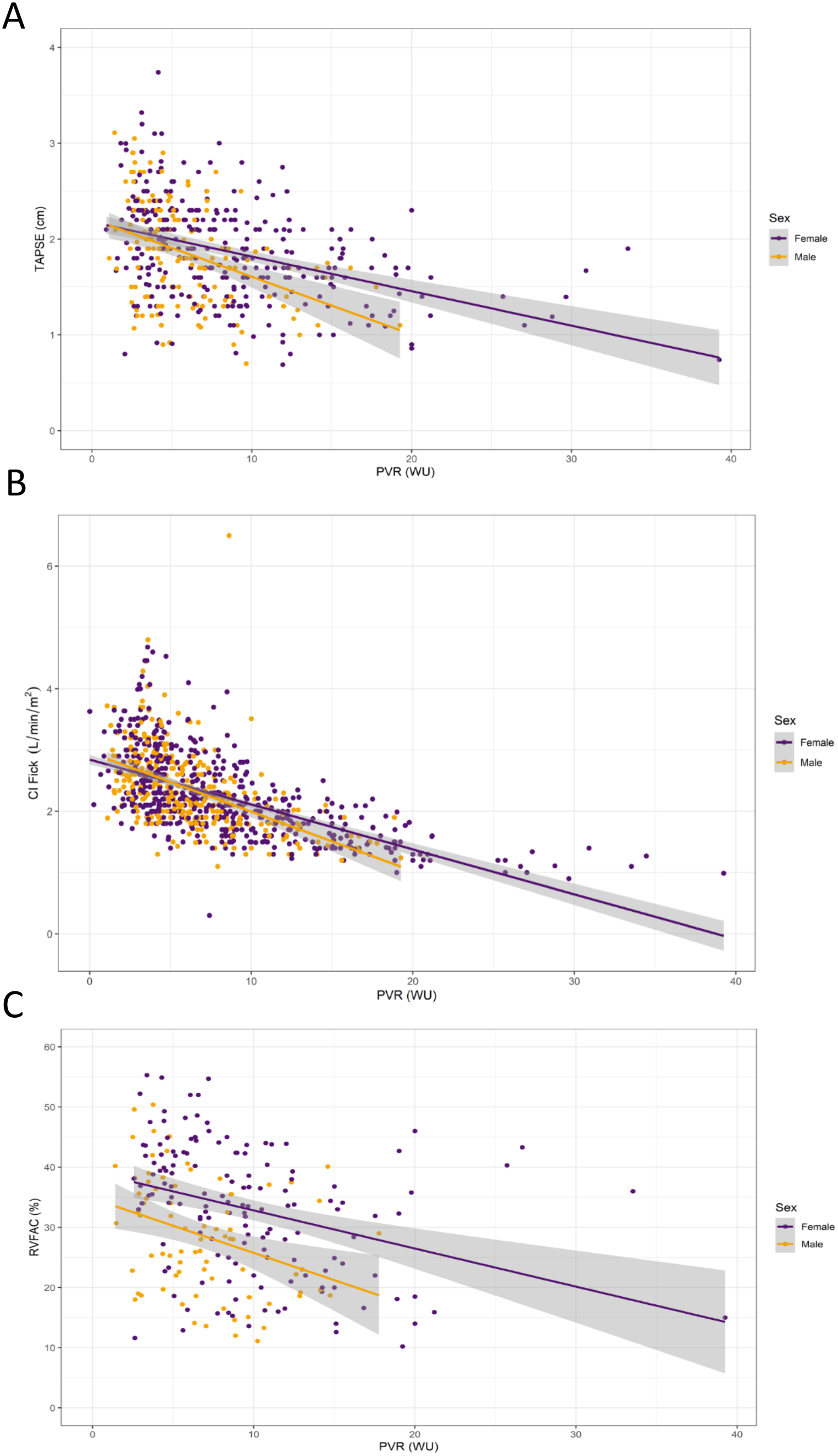
Sex-specific relationships between PVR and RV function in mixed PH cohort. **A:** Scatterplot with unadjusted regression lines and 95% confidence bands demonstrating the association between PVR and TAPSE in females and males. Higher PVR was associated with lower TAPSE in both sexes. **B:** Scatterplot with unadjusted regression lines and 95% confidence bands showing the association between PVR and CI. Higher PVR was associated with progressively lower CI in both sexes. **C:** Scatterplot with unadjusted regression lines and 95% confidence bands depicting the relationship between PVR and RVFAC. Higher PVR was associated with reduced RVFAC in both females and males.

**Table 2.** Relationship between PVR and RV function outcomes by sex in the mixed cohort.

| **Outcome** | **PVR Slope<br>(95% CI): Males** | **PVR Slope<br>(95% CI): Females** | **Interaction p-value** |
|---|---|---|---|
| TAPSE, cm | -0.062 (-0.08, -0.043) | -0.037 (-0.046, -0.028) | 0.018 |
| CI Fick, L/min/m<sup>2</sup> | -0.102 (-0.117, -0.088) | -0.076 (-0.084, -0.068) | 0.002 |
| RVFAC, % | -0.955 (-1.562, -0.348) | -0.638 (-0.97, -0.307) | 0.365 |

A similar pattern was observed for systemic flow. Lower CI was associated with higher PVR in both sexes (**Fig. 4B**, **Table 2**); however, the slope was significantly steeper among males. Each 1-WU higher PVR corresponded to a 0.102 L/min/m² lower CI among males (95% CI, −0.117 to −0.088), compared with a 0.076 L/min/m² lower CI among females (95% CI, −0.084 to −0.068), with a significant sex-by-PVR interaction (P-interaction=0.002). Because CI integrates RV contractile performance, pulmonary vascular interaction, and systemic circulatory compensation, these findings suggest that sex differences extend beyond isolated RV mechanical measurements to overall circulatory adaptation.

Notably, these findings occurred despite the fact that females carried a greater overall pulmonary vascular burden. Women exhibited higher mean PVR and were more frequently represented among patients with the most severe elevations in PVR, yet demonstrated attenuated declines in both RV systolic function and systemic flow. Thus, for a given increment in pulmonary vascular load, females experienced a smaller difference in RV performance than males. The results indicate that sex modifies the coupling between pulmonary vascular load and RV functional decline.

Females demonstrated numerically higher RVFAC values across increasing levels of pulmonary vascular load. Analysis of RVFAC demonstrated concordant findings (**Fig. 4C**, **Table 2**). A one-WU higher PVR was associated with a 0.955 percentage point lower RVFAC in males (95% CI, −1.572 to −0.338) compared with 0.638 percentage points lower among females (95% CI, −0.916 to −0.361), although the sex-by-PVR interaction did not reach statistical significance (P-interaction=0.365).

Taken together, these findings demonstrate that sex significantly modifies the relationship between pulmonary vascular afterload and RV performance. The female advantage was evident across multiple complementary measures of RV adaptation, including TAPSE, CI, and RVFAC, and was observed despite greater pulmonary vascular disease severity among women. These observations support the presence of preserved RV adaptive capacity in females exposed to chronic pulmonary vascular stress.

### Preserved Forward Flow Defines a Favorable RV Adaptation State within the CI-PVR Landscape

To determine whether adaptation states within the CI-PVR landscape corresponded to clinically meaningful differences in RV performance, TAPSE was compared across resistance-driven, intermediate, and flow-driven physiological states (**Fig. 5**). In both sexes, TAPSE differed systematically across the adaptation spectrum. Patients occupying flow-driven regions demonstrated the highest estimated TAPSE values, whereas those within resistance-driven regions exhibited the lowest TAPSE. The distribution of individual TAPSE measurements across adaptation states demonstrated similar patterns, with higher observed TAPSE values among flow-driven patients and lower values among resistance-driven patients (**Suppl. Fig. 1**). Compared with resistance-driven physiology, flow-driven physiology was associated with substantially higher TAPSE in both females and males, supporting preservation of forward flow as a marker of favorable RV adaptation. Intermediate states generally demonstrated values between these extremes.

**Figure 5.**
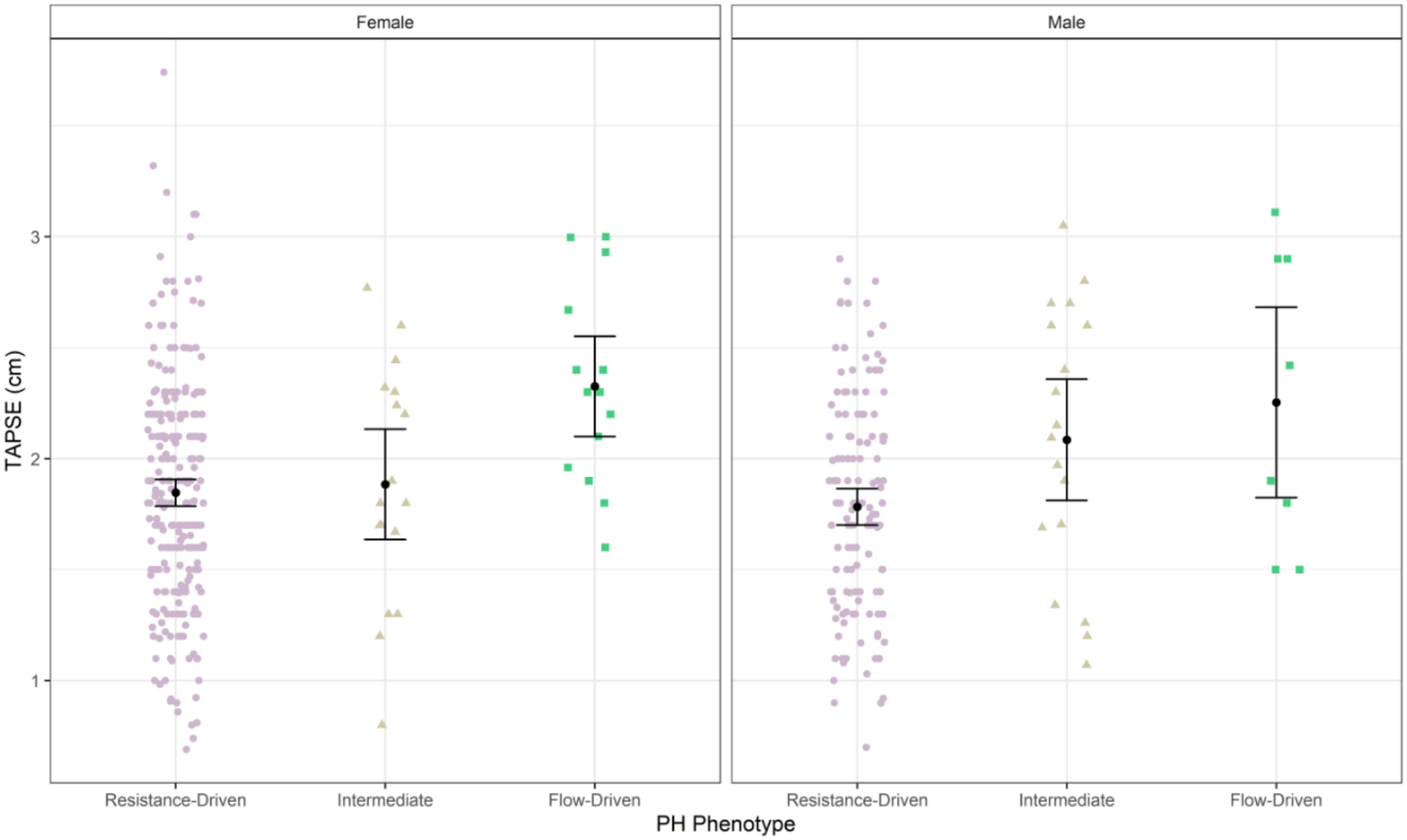
Sex-dependent differences in RV adaptation. Mean TAPSE among resistance-driven, intermediate, and flow-driven PH phenotypes stratified by sex. Black points and bars indicate the means and 95% confidence intervals derived from unadjusted linear regression models with robust variance estimation using the resistance-driven phenotype as the reference category.

Compared with resistance-driven physiology, flow-driven physiology was associated with substantially better RV function in both sexes. Among females, flow-driven physiology was associated with a 0.479-cm higher TAPSE (95% CI, 0.206–0.752). Among males, the corresponding difference was 0.466 cm (95% CI, 0.104–0.829) (**Table 3**). The magnitude of improvement was remarkably similar between sexes, indicating that preservation of forward flow identifies a favorable adaptation state regardless of biological sex.

**Table 3.** Difference in TAPSE between PH phenotypes in the mixed cohort.

| **Sex** | **Difference (95% CI)** |  |  |
|  | **Intermediate<br>vs. Resistance-Driven** | **Flow-Driven<br>vs. Resistance-Driven** | **Flow-Driven<br>vs. Intermediate** |
|---|---|---|---|
| Female | 0.036 (-0.219, 0.292) | 0.479 (0.248, 0.709) | 0.442 (0.11, 0.775) |
| Male | 0.299 (0.012, 0.587) | 0.466 (0.034, 0.899) | 0.167 (-0.34, 0.674) |

Intermediate physiology demonstrated more modest effects. Among females, TAPSE did not differ significantly between intermediate and resistance-driven states (difference 0.036 cm; 95% CI, −0.213 to 0.285). In contrast, males with intermediate physiology demonstrated significantly higher TAPSE than resistance-driven males (difference 0.299 cm; 95% CI, 0.049–0.550).

Importantly, the interaction between sex and adaptation phenotype was not statistically significant (P-interaction=0.404), indicating that the beneficial association between flow preservation and RV function was observed in both sexes. Thus, while sex influenced the slope of RV adaptation to higher afterload, preservation of forward flow identified a favorable physiological profile independent of sex.

### Sex Modifies RV Adaptation to Pulmonary Vascular Load in Group 3 PH

To determine whether sex-dependent differences in RV adaptation were attributable primarily to differences in PH subtype distribution, we performed a pre-specified subgroup analysis among patients with Group 3 PH. This subgroup represents a clinically distinct population characterized by chronic lung disease and hypoxia-associated pulmonary vascular stress. Despite a more homogeneous disease context, substantial heterogeneity in the relationship between pulmonary vascular load and RV performance remained evident.

The Group 3 PH subgroup included 220 patients, including 111 women (50.5%) and 109 men (49.5%), with a mean age at diagnosis of 65.9 ± 11.5 years (**Table 4**). The majority of patients were classified as WHO Functional Class III (77.4%), with smaller proportions in Class II (12.4%) and Class IV (9.1%). Most patients were White (85.0%), and the mean body mass index was 30.9 ± 7.9 kg/m².

**Table 4.** The Group 3 PH cohort characteristics.

| **Characteristics** | **Overall** | **Female** | **Male (n=109)** |
|  | **(n=220)** | **(n=111)** |  |
|---|---|---|---|
| *Age at diagnosis, years* |  |  |  |
| Mean (SD) | 65.9 (11.5) | 64.6 (11.5) | 67.2 (11.3) |
| (Min, Max) | (26.2, 90.2) | (26.2, 84.5) | (31.3, 90.2) |
| *Age-based Menopausal Status* |  |  |  |
| Premenopausal (< 45 years) | 8 (3.6%) | 8 (7.2%) | 0 (0.0%) |
| Transitional (45-55 years) | 10 (4.5%) | 10 (9.0%) | 0 (0.0%) |
| Postmenopausal (> 55 years) | 93 (42.3%) | 93 (83.8%) | 0 (0.0%) |
| Not Applicable | 109 (49.5%) | 0 (0.0%) | 109 (100.0%) |
| *Race/Ethnicity* |  |  |  |
| American Indian or Alaskan Native | 2 (0.9%) | 2 (1.8%) | 0 (0.0%) |
| Asian | 2 (0.9%) | 1 (0.9%) | 1 (0.9%) |
| Black | 22 (10.0%) | 12 (10.8%) | 10 (9.2%) |
| Hispanic |  |  |  |
| Native Hawaiian or Pacific Islander | 0 (0.0%) | 0 (0.0%) | 0 (0.0%) |
| Other race | 1 (0.5%) | 1 (0.9%) | 0 (0.0%) |
| White | 187 (85.0%) | 93 (83.8%) | 94 (86.2%) |
| Missing | 5 (2.3%) | 5 (2.3%) | 5 (2.3%) |
| *BMI* |  |  |  |
| Mean (SD) | 30.9 (7.9) | 30.8 (7.9) | 30.9 (7.9) |
| (Min, Max) | (14.7, 55.8) | (14.7, 50.4) | (19.6, 55.8) |
| *PH Functional Class* |  |  |  |
| 1 | 1 (0.5%) | 1 (1.0%) | 0 (0.0%) |
| 2 | 23 (12.4%) | 23 (12.4%) | 23 (12.4%) |
| 3 | 144 (77.4%) | 74 (77.1%) | 70 (77.8%) |
| 4 | 17 (9.1%) | 9 (9.4%) | 8 (8.9%) |
| 5 | 1 (0.5%) | 1 (1.0%) | 0 (0.0%) |
| *Group 3 Etiology* |  |  |  |
| COPD | 75 (34.1%) | 48 (43.2%) | 27 (24.8%) |
| ILD | 103 (46.8%) | 51 (45.9%) | 52 (47.7%) |
| OSA | 15 (6.8%) | 15 (6.8%) | 15 (6.8%) |
| Developmental Lung Disease | 0 (0.0%) | 0 (0.0%) | 0 (0.0%) |
| Alveolar Hypoventilation Disorders | 3 (1.4%) | 2 (1.8%) | 1 (0.9%) |
| CPFE | 23 (10.5%) | 3 (2.7%) | 20 (18.3%) |
| Obesity-Related | 0 (0.0%) | 0 (0.0%) | 0 (0.0%) |
| Missing | 1 (0.5%) | 1 (0.5%) | 1 (0.5%) |
| *S′, cm/s* |  |  |  |
| Mean (SD) | 11.0 (2.9) | 10.9 (2.1) | 11.1 (3.4) |
| (Min, Max) | (1.4, 19.0) | (6.0, 16.6) | (1.4, 19.0) |
| Missing | 130 (59.1%) | 70 (63.1%) | 60 (55.0%) |
| *RVEF, %* |  |  |  |
| Mean (SD) | 37.6 (13.8) | 38.6 (13.7) | 36.4 (14.6) |
| (Min, Max) | (19.0, 59.0) | (19.0, 59.0) | (21.0, 57.0) |
| Missing | 198 (90.0%) | 99 (89.2%) | 99 (90.8%) |
| *TAPSE, cm* |  |  |  |
| Mean (SD) | 1.9 (0.5) | 1.9 (0.4) | 1.8 (0.5) |
| (Min, Max) | (0.7, 3.1) | (0.9, 2.9) | (0.7, 3.1) |
| Missing | 96 (43.6%) | 50 (45.0%) | 46 (42.2%) |
| *RVFAC, %* |  |  |  |
| Mean (SD) | 29.0 (10.6) | 30.1 (10.9) | 27.7 (10.3) |
| (Min, Max) | (10.2, 54.7) | (10.2, 54.7) | (11.1, 49.6) |
| Missing | 132 (60.0%) | 63 (56.8%) | 69 (63.3%) |
| *CI Fick, L/min/m<sup>2</sup>* |  |  |  |
| Mean (SD) | 2.3 (0.6) | 2.1 (0.5) | 2.4 (0.7) |
| (Min, Max) | (1.1, 6.5) | (1.1, 3.5) | (1.3, 6.5) |
| Missing | 1 (0.5%) | 0 (0.0%) | 1 (0.9%) |
| *mPAP (mmHg)* |  |  |  |
| Mean (SD) | 39.6 (11.6) | 40.8 (12.8) | 38.4 (10.1) |
| (Min, Max) | (20.0, 81.0) | (21.0, 81.0) | (20.0, 64.0) |
| *PCWP (mmHg)* |  |  |  |
| Mean (SD) | 11.6 (5.3) | 11.9 (6.2) | 11.3 (4.2) |
| (Min, Max) | (1.0, 48.0) | (3.0, 48.0) | (1.0, 25.0) |
| *CO Fick (L/min)* |  |  |  |
| Mean (SD) | 4.4 (1.2) | 4.0 (1.0) | 4.8 (1.3) |
| (Min, Max) | (1.8, 10.0) | (1.8, 7.0) | (2.6, 10.0) |
| *PVR* |  |  |  |
| Mean (SD) | 7.1 (4.1) | 8.1 (4.7) | 6.1 (3.1) |
| (Min, Max) | (0.2, 20.5) | (0.2, 20.5) | (1.1, 16.5) |
| *PH Phenotype* |  |  |  |
| Flow-Driven | 9 (4.1%) | 2 (1.8%) | 7 (6.4%) |
| Intermediate/Mixed Zone | 13 (5.9%) | 4 (3.6%) | 9 (8.3%) |
| Resistance-Driven | 197 (89.5%) | 105 (94.6%) | 92 (84.4%) |
| Missing | 1 (0.5%) | 0 (0.0%) | 1 (0.9%) |

Interstitial lung disease (46.8%) and chronic obstructive pulmonary disease (34.1%) were the predominant Group 3 PH etiologies, followed by combined pulmonary fibrosis and emphysema (10.5%) and obstructive sleep apnea (6.8%). Hemodynamically, patients demonstrated significant precapillary PH, with mPAP of 39.6±11.6 mmHg, PCWP of 11.6±5.3 mmHg, CO of 4.4±1.2 L/min, and PVR of 7.1±4.1 WU. Women exhibited higher PVR compared with men (8.1±4.7 vs. 6.1±3.1 WU), accompanied by lower CO (4.0±1.0 vs. 4.8±1.3 L/min).

Despite substantial pulmonary vascular loading, RV systolic function parameters were relatively preserved, with mean TAPSE of 1.9±0.5 cm, RVFAC of 29.0±10.6%, and RVEF of 37.6±13.8% among available measurements. When classified according to the CI-PVR hemodynamic landscape, the majority of patients exhibited a resistance-driven phenotype (89.5%), whereas only 5.9% and 4.1% occupied intermediate/mixed and flow-driven regions, respectively. These findings establish Group 3 PH as a predominantly resistance-driven cohort with substantial RV pressure loading, providing a clinically relevant population for evaluating sex-dependent differences in RV adaptation.

Higher PVR was associated with lower RV function across all three measures (**Fig. 6**). Analysis of TAPSE demonstrated a similar inverse relationship between pulmonary vascular load and RV function in both sexes (**Fig. 6A**, **Table 5**). Higher PVR was associated with lower TAPSE in both males and females, with a steeper negative slope among males (−0.064 cm/WU) compared with females (−0.039 cm/WU). Although the sex-by-PVR interaction did not reach statistical significance (P-interaction=0.255), females demonstrated consistently higher TAPSE values across higher levels of pulmonary vascular load, mirroring the adaptation pattern observed in the overall cohort.

**Figure 6.**
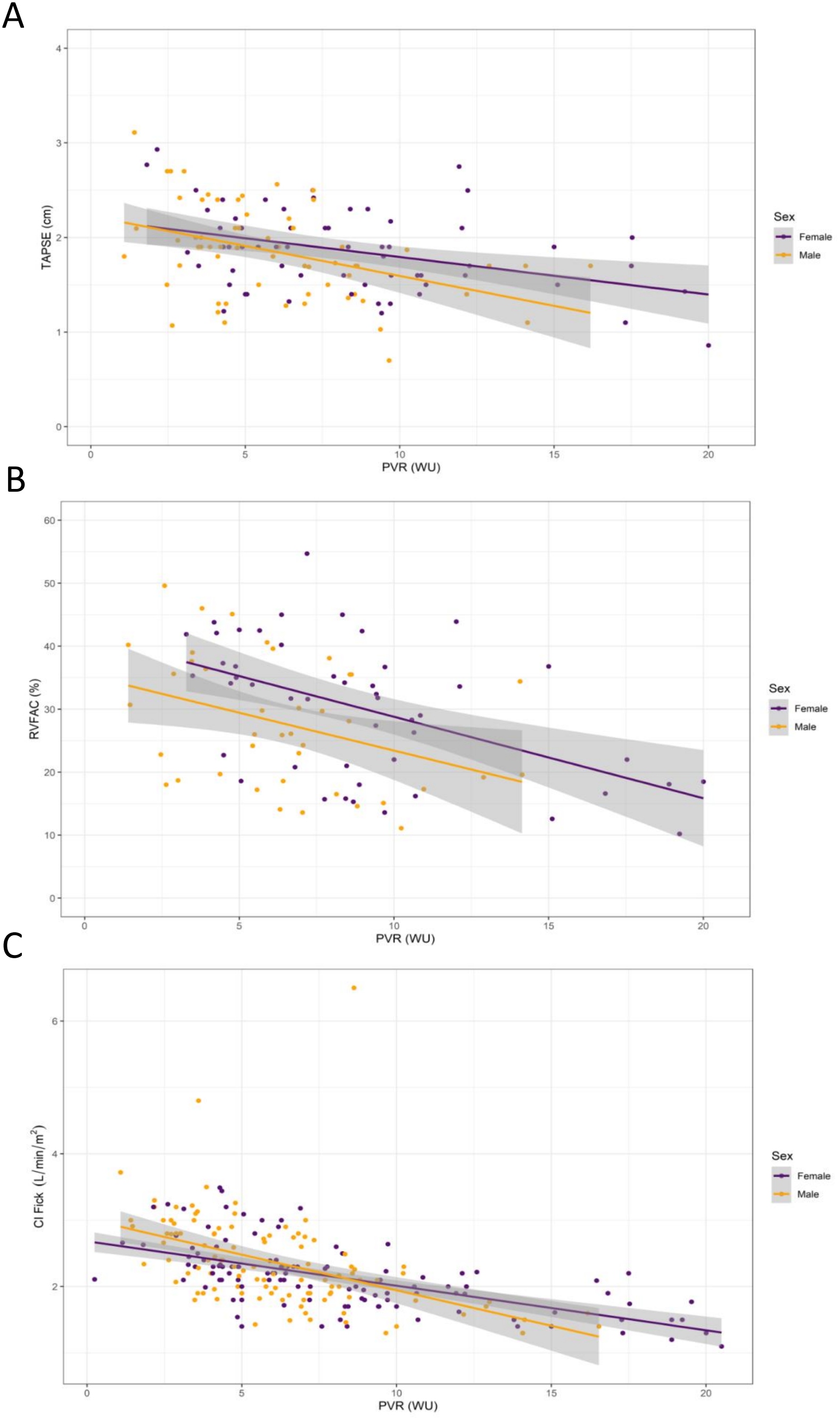
Sex-specific relationships between PVR and RV function in Group 3 PH cohort. **A:** Scatterplot with unadjusted regression lines and 95% confidence bands demonstrating the association between PVR and TAPSE in females and males. Higher PVR was associated with lower TAPSE in both sexes. **B:** Scatterplot with unadjusted regression lines and 95% confidence bands depicting the relationship between PVR and RVFAC. Higher PVR was associated with reduced RVFAC in both females and males. **C:** Scatterplot with unadjusted regression lines and 95% confidence bands showing the association between PVR and CI. Higher PVR was associated with progressively lower CI in both sexes.

**Table 5.** Relationship between PVR and RV function outcomes by sex in the Group 3 PH cohort.

| **Outcome** | **PVR Slope<br>(95% CI): Males** | **PVR Slope<br>(95% CI): Females** | **Interaction p-value** |
|---|---|---|---|
| TAPSE, cm | -0.064 (-0.098, -0.03) | -0.039 (-0.064, -0.014) | 0.255 |
| CI Fick, L/min/m<sup>2</sup> | -0.11 (-0.14, -0.08) | -0.066 (-0.08, -0.052) | 0.009 |
| RVFAC, % | -1.262 (-2.243, -0.28) | -1.277 (-1.733, -0.822) | 0.978 |

A directionally consistent pattern was observed for RVFAC (**Fig. 6B**, **Table 5**). A one-WU higher PVR was associated with a 1.26 percentage-point lower RVFAC among males and a 1.28 percentage-point lower RVFAC among females, with no evidence of a sex-by-PVR interaction (P-interaction=0.978). Although females maintained numerically higher RVFAC values across much of the PVR range, the association was comparable between sexes.

In contrast, CI demonstrated a significant difference between the sexes in the association with pulmonary vascular load (**Fig. 6C**, **Table 5**). A one-WU higher PVR was associated with a 0.110 L/min/m^2^-lower CI among males, compared with 0.066 L/min/m² lower among females, resulting in a significant sex-by-PVR interaction (P-interaction=0.009). Thus, within Group 3 PH, the significance of the interaction between PVR and sex depended on the specific measure of RV function examined.

### Analysis According to Age-based Menopausal Status

To explore whether RV adaptation in females differed by menopausal status, analyses were performed among female participants in the mixed PH cohort using age-defined menopausal categories. Based on the chosen cutoffs, the youngest age group would likely be predominantly premenopausal and the oldest age group – predominantly postmenopausal. Across all age groups, higher PVR was associated with lower TAPSE, CI, and RVFAC (**Suppl. Fig. 2**).

However, the association between RV function and PVR was comparable across age groups for all RV function measures (**Suppl. Table 1**). A 1-WU higher PVR was associated with a 0.025cm lower PVR in women from the youngest age group, compared to 0.038cm lower in women from the oldest age group (P-interaction=0.308). Similarly, association in CI with a 1-WU higher PVR ranged from −0.082 to −0.072 L/min/m² (P-interaction=0.285), and RVFAC slopes were nearly identical across menopausal groups (P-interaction=0.985). Adjustment for age at diagnosis produced virtually identical estimates and did not alter any interaction results (**Suppl. Table 2**). Collectively, these findings indicate that age-defined menopausal status was not associated with differential RV adaptation to increasing pulmonary vascular load in women, suggesting that the female advantage in RV resilience observed in the overall cohort cannot be readily explained by menopausal status alone.

### Analysis According to Age Groups

We performed a further exploratory analysis to assess whether sex differences in the relationship between PVR and RV function varied across five age groups (<45, 45–54, 55–64, 65–74, and ≥75 years). PVR was negatively associated with TAPSE and CI across most age strata in both sexes, whereas RVFAC estimates were more variable (**Suppl. Fig. 3, Suppl. Table 3**). For TAPSE, the difference in PVR-associated slopes between males and females was more pronounced in the younger age groups, particularly among participants younger than 45 years (difference in slopes, males minus females: −0.062; 95% CI, −0.098 to −0.026), but was smaller in the older groups. In contrast, sex differences in the PVR-CI relationship varied across age groups without a consistent age-related pattern, while differences in the PVR–RVFAC relationship were variable in both magnitude and direction (**Suppl. Tables 4 and 5**). Consistent with these observations, the overall PVR × sex × age-group interaction was not statistically significant for TAPSE (P = 0.199), CI (P = 0.307), or RVFAC (P = 0.274). Thus, although some subgroup differences were observed, we found no statistically significant evidence of a consistent age-related variation in sex differences in the relationship between PVR and RV function.

## DISCUSSION

In this study, we demonstrate three principal findings. First, integration of PVR and CI into a hemodynamic adaptation landscape revealed substantial physiological heterogeneity among patients with similar pulmonary vascular load, indicating that PVR alone incompletely characterizes RV adaptation. Second, biological sex significantly modified the relationship between pulmonary vascular load and RV performance, with females exhibiting less steep slopes in the association between RV function outcomes and pulmonary vascular load. Third, these sex-dependent differences were directionally reproduced within the Group 3 PH subgroup despite less consistent differences in echocardiographic measures of RV systolic function, although they did not reach statistical significance in the primary outcome of TAPSE. Together, these findings suggest that sex is an important modifier of RV adaptation and that preservation of forward flow represents a key physiological dimension of RV performance beyond PVR alone.

The concept that RV adaptation, rather than pulmonary vascular disease itself, determines outcome has emerged as a central paradigm in PH over the past two decades (18, 19). Prior reviews have emphasized that survival in PH depends on the ability of the RV to adapt to increasing afterload rather than the absolute magnitude of pulmonary vascular disease, introducing the concept of the cardiopulmonary unit as an integrated physiological system (3, 20). Subsequent work further refined this framework by demonstrating that RV-pulmonary arterial (RV-PA) coupling reflects the balance between ventricular contractility and vascular load and that progressive RV-PA uncoupling ultimately leads to RV failure (21–23). Tello et al. demonstrated that simplified clinical measures of RV-PA coupling correlate with invasive indices of ventricular adaptation, supporting the concept that RV performance should be interpreted relative to vascular load rather than in isolation (24).

Our findings extend these concepts by demonstrating that considerable physiological heterogeneity exists even among patients with similar PVR. Within the CI-PVR landscape, patients with nearly identical PVR frequently exhibited markedly different levels of preserved systemic flow and RV function. These observations indicate that pulmonary vascular load alone cannot fully explain functional adaptation to chronic pressure overload. Rather, RV adaptation appears to reflect the integrated performance of the RV-pulmonary vascular unit, in which PVR represents the magnitude of hemodynamic stress whereas CI reflects the effectiveness with which the RV maintains forward flow under that stress. This interpretation is consistent with the contemporary concept of RV-PA coupling, whereby RV performance depends on the dynamic interaction between ventricular contractility and pulmonary vascular afterload rather than either component in isolation, and failure develops when compensatory increases in RV contractility are no longer sufficient to maintain forward flow (6, 25, 26).

Importantly, the CI-PVR landscape reflects a continuum of cardiopulmonary physiology rather than clearly separated physiological categories. Resistance-driven, intermediate, and flow-preserved regions therefore represent positions within a broader continuum of cardiopulmonary adaptation rather than distinct disease entities. This interpretation is consistent with the substantial overlap observed across WHO PH groups in our cohort and suggests that, despite diverse initiating pulmonary vascular and cardiopulmonary insults, common principles of RV adaptation and failure may contribute to disease progression across PH subtypes (3, 19, 27).

The observation that patients occupying flow-preserved regions maintained significantly better TAPSE despite comparable pulmonary vascular burden further supports the physiological relevance of this framework. Together, these findings suggest that integrating measures of pulmonary vascular load and systemic flow provides a more comprehensive representation of RV adaptation than either variable alone.

Sex differences in RV adaptation represent one of the most intriguing observations in pulmonary vascular disease (28, 29). Multiple clinical studies have demonstrated that women with pulmonary arterial hypertension (PAH, Group 1 PH) generally exhibit better RV function and improved survival despite a higher prevalence of disease (a phenomenon commonly referred to as the “sex paradox” or “estrogen paradox”) (12, 13, 30). Jacobs et al. demonstrated that superior RV function largely explained the female survival advantage in idiopathic PAH (31), while subsequent imaging studies by Swift et al. showed that women maintain more favorable RV remodeling and systolic function than men despite comparable pulmonary vascular load (32).

Our findings extend these observations in several important ways. Rather than comparing RV function between the sexes, we examined the association of RV performance with PVR at single time-point for males and females and compared results. Females exhibited a significantly smaller association between TAPSE and CI with PVR while having higher overall PVR on average and greater representation among patients with severe pulmonary vascular disease. These findings indicate that biological sex modifies the relationship between pulmonary vascular afterload and RV performance, which may suggest differences in the adaptive response itself rather than simply differences in baseline ventricular function.

Among the complementary measures of RV performance examined, CI emerged as the most sensitive indicator of sex-dependent adaptation. Whereas TAPSE and RVFAC demonstrated concordant directional trends, CI exhibited the interaction with sex in both the overall cohort and the Group 3 PH subgroup. This observation is physiologically important because CI integrates RV contractile performance, RV-PA coupling, preload, and systemic circulatory compensation. Thus, preservation of CI likely reflects maintenance of overall cardiopulmonary function rather than isolated preservation of myocardial shortening (3, 20, 27). The persistence of this finding within Group 3 PH suggests that sex-dependent preservation of RV adaptation extends beyond Group 1 PH and may represent a broader biological feature of chronic pulmonary vascular disease; however, this finding may simply be reflective of the higher statistical power available in the CI analyses due to larger sample size.

These findings are consistent with prior studies demonstrating that sex differences in outcomes in PH are closely linked to differential RV adaptation. Jacobs et al. reported that superior RV function was a major determinant of the female survival advantage in idiopathic PAH, suggesting that preserved RV performance contributes to sex-dependent clinical resilience (31). Furthermore, invasive pressure–volume analyses by Tello et al. demonstrated that women with Group 1 PH exhibit higher RV contractility and more favorable RV-PA coupling (higher Ees/Ea ratio) compared with men despite similar RV afterload, providing direct physiological evidence that women maintain more efficient adaptation to chronic pulmonary vascular stress (33).

Although the present study was not designed to define molecular mechanisms, several biological pathways may contribute to the observed sex-dependent differences in RV adaptation. Experimental and clinical studies suggest that estrogen signaling promotes adaptive cardiovascular remodeling through effects on mitochondrial function, myocardial energetics, angiogenesis, inflammation, and extracellular matrix regulation, whereas androgen signaling may contribute to more maladaptive hypertrophic and fibrotic responses under chronic pressure stress (34–36). In PH, the RV demonstrates substantial biological plasticity, with the transition from compensated adaptation to failure involving alterations in metabolism, inflammation, fibrosis, angiogenesis, and myocardial energetics (4, 37). Together, these pathways provide a mechanistic framework through which sex hormones may influence RV resilience during chronic pulmonary vascular stress.

Our observation that females maintained systemic flow despite higher pulmonary vascular resistance is compatible with these experimental findings. Preservation of forward flow likely reflects integrated maintenance of RV contractility and RV-PA coupling rather than differences in pulmonary vascular disease alone. Future studies combining invasive hemodynamic phenotyping with cardiac magnetic resonance imaging, pressure-volume analysis, and molecular profiling will be necessary to define the biological pathways responsible for this enhanced adaptive phenotype.

The present findings have several potential clinical implications. First, they reinforce the concept that PVR alone provides an incomplete assessment of disease severity. Patients with similar afterload may exhibit markedly different levels of preserved systemic flow and RV performance, emphasizing that evaluation of the RV response to vascular stress is essential for comprehensive physiological phenotyping.

Second, our findings suggest that CI may represent a particularly informative measure of integrated RV adaptation. Unlike isolated echocardiographic measurements, CI reflects the combined effects of RV contractility, RV-PA coupling, preload, and systemic compensation. Its consistent association with sex-dependent adaptation in both the overall cohort and Group 3 PH highlights its potential utility as a physiological marker of RV resilience.

Third, incorporation of biological sex into the interpretation of RV adaptation may improve risk stratification and therapeutic evaluation. Current clinical practice generally applies identical hemodynamic thresholds to men and women despite increasing evidence that RV responses to chronic pulmonary vascular loading differ substantially by sex. Future studies should determine whether sex-specific trajectories of RV adaptation identify patients who are most likely to benefit from therapies targeting the RV in addition to the pulmonary circulation.

### Limitations

Several limitations should be acknowledged. First, this was a retrospective single-center study and therefore remains subject to confounding and selection bias. Second, echocardiographic measurements of TAPSE and RVFAC were unavailable in all patients, reducing sample size for some analyses. Third, the adaptation landscape was derived from resting invasive hemodynamics and requires validation in longitudinal cohorts incorporating exercise physiology, serial imaging, and clinical outcomes. Fourth, hormonal status and circulating sex hormone concentrations were unavailable, precluding direct mechanistic evaluation of the observed sex differences. Finally, because our analyses were cross-sectional, the observed adaptation patterns may not accurately reflect true longitudinal PVR trajectories. *Conclusions*

Our findings support a conceptual shift in the assessment of PH from isolated measures of pulmonary vascular disease toward integrated evaluation of RV adaptation. A hemodynamic landscape defined by PVR and CI revealed substantial physiological heterogeneity beyond conventional hemodynamic metrics, while biological sex consistently modified the relationship between pulmonary vascular load and RV performance. The preservation of systemic flow despite higher afterload, particularly among women, suggests that CI captures an integrated aspect of RV adaptation not reflected by PVR alone. These findings provide a physiological framework for understanding RV heterogeneity in PH and support future studies aimed at integrating hemodynamic phenotyping with molecular mechanisms and longitudinal clinical outcomes.

## Data Availability

The data supporting the findings of this study are available from the corresponding author upon reasonable request and subject to approval by the appropriate institutional review bodies. The data are not publicly available because they contain clinical information subject to institutional data-sharing and patient privacy restrictions.

## Funding acknowledge

American Heart Association 25IAUST1363304 (A.B.), Minnesota/Mayo Partnership for Biotechnology and Medical Genomics MNP #24.04 (A.B.), NIH NCATS UM1TR004405 (J.F., K.R.).

---

**Supplemental Table 1.**
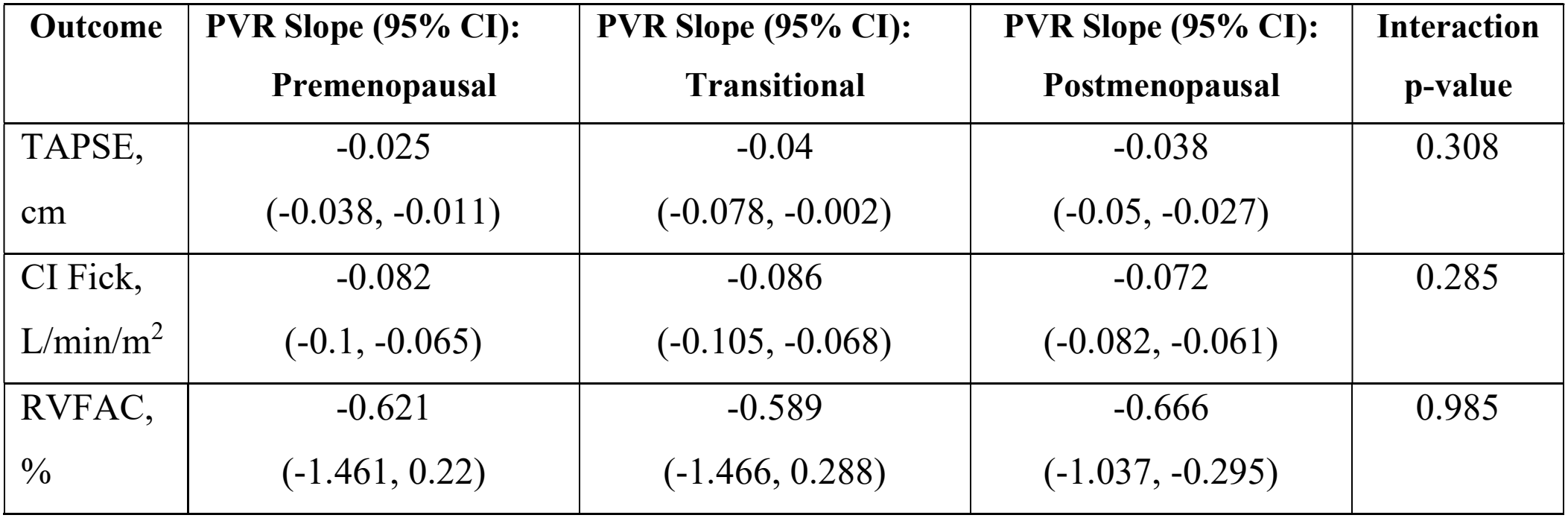
Relationship between PVR and RV function outcomes by age-based menopausal status in mixed cohort (without adjustment for age at diagnosis)

**Supplemental Table 2.** Relationship between PVR and RV function outcomes by age-based menopausal status in mixed cohort (with adjustment for age at diagnosis)

| **Outcome** | **PVR Slope (95% CI): Premenopausal** | **PVR Slope (95% CI): Transitional** | **PVR Slope (95% CI): Postmenopausal** | **Interaction p-value** |
|---|---|---|---|---|
| TAPSE, cm | -0.026<br>(-0.039, -0.013) | -0.038<br>(-0.077, 0) | -0.039<br>(-0.051, -0.028) | 0.315 |
| CI Fick, L/min/m<sup>2</sup> | -0.084<br>(-0.102, -0.066) | -0.086<br>(-0.105, -0.068) | -0.072<br>(-0.082, -0.062) | 0.281 |
| RVFAC, % | -0.618<br>(-1.459, 0.223) | -0.593<br>(-1.477, 0.29) | -0.666<br>(-1.039, -0.292) | 0.986 |

**Supplemental Table 3.** Sample size by sex and age group for each analysis.

| **Outcome** | **Sex** | **Age <45** | **Age 45-54** | **Age 55-64** | **Age 65-74** | **Age 75+** |
|---|---|---|---|---|---|---|
| TAPSE | Female | 56 | 41 | 83 | 82 | 39 |
|  | Male | 20 | 24 | 40 | 46 | 29 |
| CI Fick | Female | 89 | 76 | 145 | 154 | 88 |
|  | Male | 32 | 56 | 81 | 86 | 56 |
| RVFAC | Female | 25 | 18 | 43 | 41 | 17 |
|  | Male | 9 | 14 | 19 | 20 | 14 |

**Supplemental Table 4.** Difference in relationship between PVR and RV function outcomes by sex within age groups.

| **Outcome** | **Difference in Slope (95% CI): Males vs Females** |  |  |  |  | **PVR × Sex × Age-group Interaction** |
|  | **Age <45** | **Age 45-54** | **Age 55-64** | **Age 65-74** | **Age 75+** |  |
|---|---|---|---|---|---|---|
| TAPSE, cm | -0.062<br>(-0.098, -0.026) | -0.055<br>(-0.122, 0.013) | -0.005<br>(-0.038, 0.028) | -0.028<br>(-0.071, 0.015) | -0.010<br>(-0.098, 0.078) | 0.199 |
| CI Fick, L/min/m<sup>2</sup> | -0.024<br>(-0.061, 0.013) | -0.003<br>(-0.036, 0.030) | -0.031<br>(-0.064, 0.002) | -0.026<br>(-0.053, 0.001) | -0.084<br>(-0.150, -0.018) | 0.307 |
| RVFAC, % | 0.532<br>(-1.222, 2.286) | -1.213<br>(-2.525, 0.100) | 0.004<br>(-1.022, 1.030) | -0.799<br>(-2.349, 0.751) | 1.046<br>(-0.982, 3.074) | 0.274 |

**Supplemental Table 5.** Relationship between PVR and RV function outcomes by sex within age groups.

| **Outcome** | **Sex** | **Slope (95% CI)** |  |  |  |  |
|  |  | **Age <45** | **Age 45-54** | **Age 55-64** | **Age 65-74** | **Age 75+** |
|---|---|---|---|---|---|---|
| TAPSE, cm | Male | -0.088<br>(-0.122, -0.054) | -0.093<br>(-0.149, -0.038) | -0.043<br>(-0.072, -0.013) | -0.068<br>(-0.107, -0.030) | -0.057<br>(-0.137, 0.022) |
|  | Female | -0.026<br>(-0.039, -0.013) | -0.039<br>(-0.077, 0.000) | -0.038<br>(-0.052, -0.023) | -0.040<br>(-0.059, -0.021) | -0.047<br>(-0.085, -0.010) |
| CI Fick, L/min/m<sup>2</sup> | Male | -0.107<br>(-0.141, -0.074) | -0.089<br>(-0.117, -0.062) | -0.100<br>(-0.130, -0.070) | -0.100<br>(-0.123, -0.076) | -0.163<br>(-0.226, -0.100) |
|  | Female | -0.083<br>(-0.102, -0.065) | -0.086<br>(-0.105, -0.068) | -0.069<br>(-0.083, -0.055) | -0.073<br>(-0.086, -0.060) | -0.079<br>(-0.098, -0.061) |
| RVFAC, % | Male | -0.020<br>(-1.640, 1.601) | -1.859<br>(-2.819, -0.898) | -0.619<br>(-1.570, 0.333) | -1.587<br>(-2.895, -0.278) | 0.739<br>(-0.988, 2.465) |
|  | Female | -0.551<br>(-1.340, 0.237) | -0.646<br>(-1.562, 0.271) | -0.623<br>(-1.014, -0.232) | -0.788<br>(-1.600, 0.023) | -0.308<br>(-1.381, 0.766) |

**Suppl. Figure 1.**
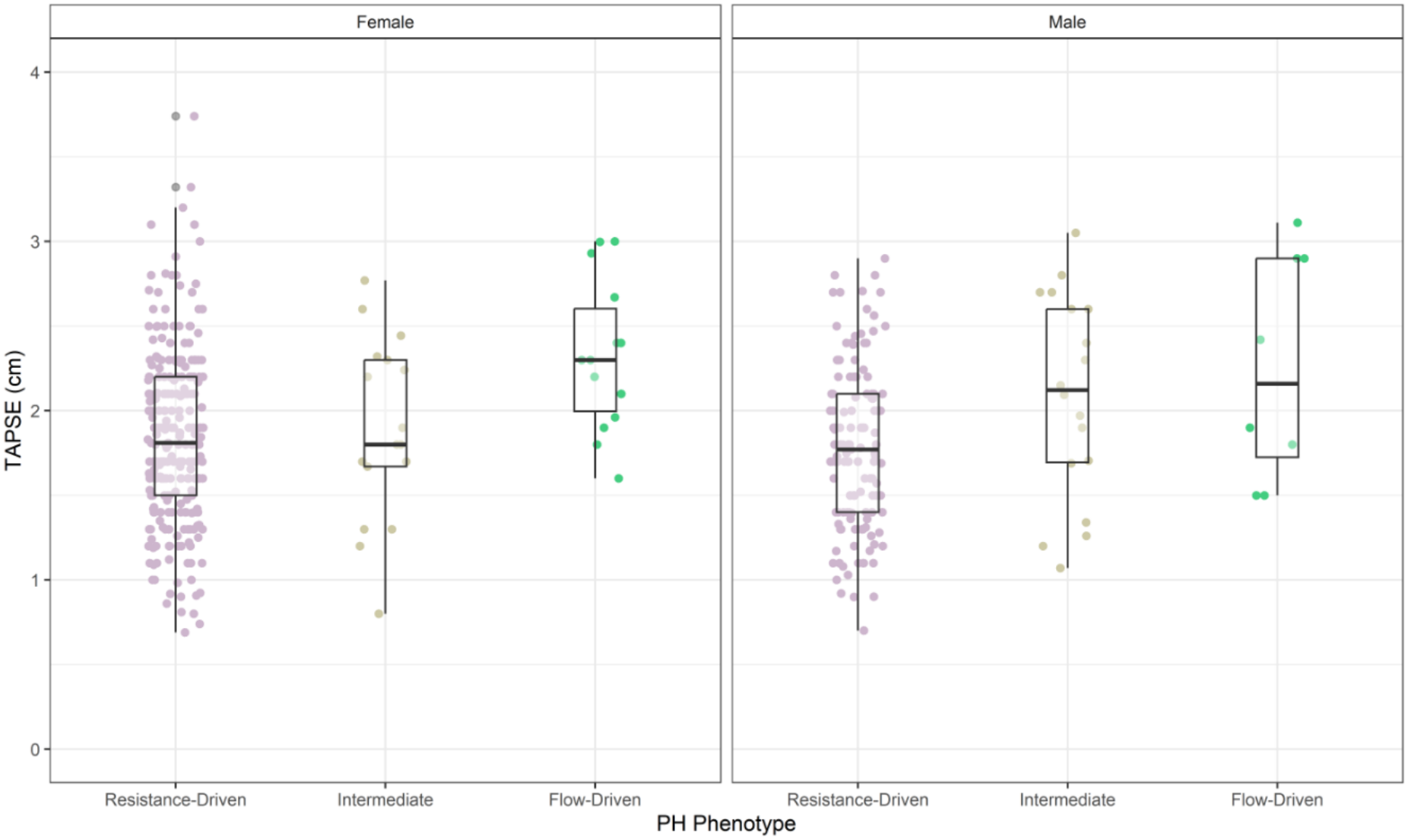
Distribution of TAPSE values across CI-PVR adaptation phenotypes in mixed cohort. Individual TAPSE measurements are shown with overlaid box plots demonstrating median and interquartile range.

**Suppl. Figure 2.**
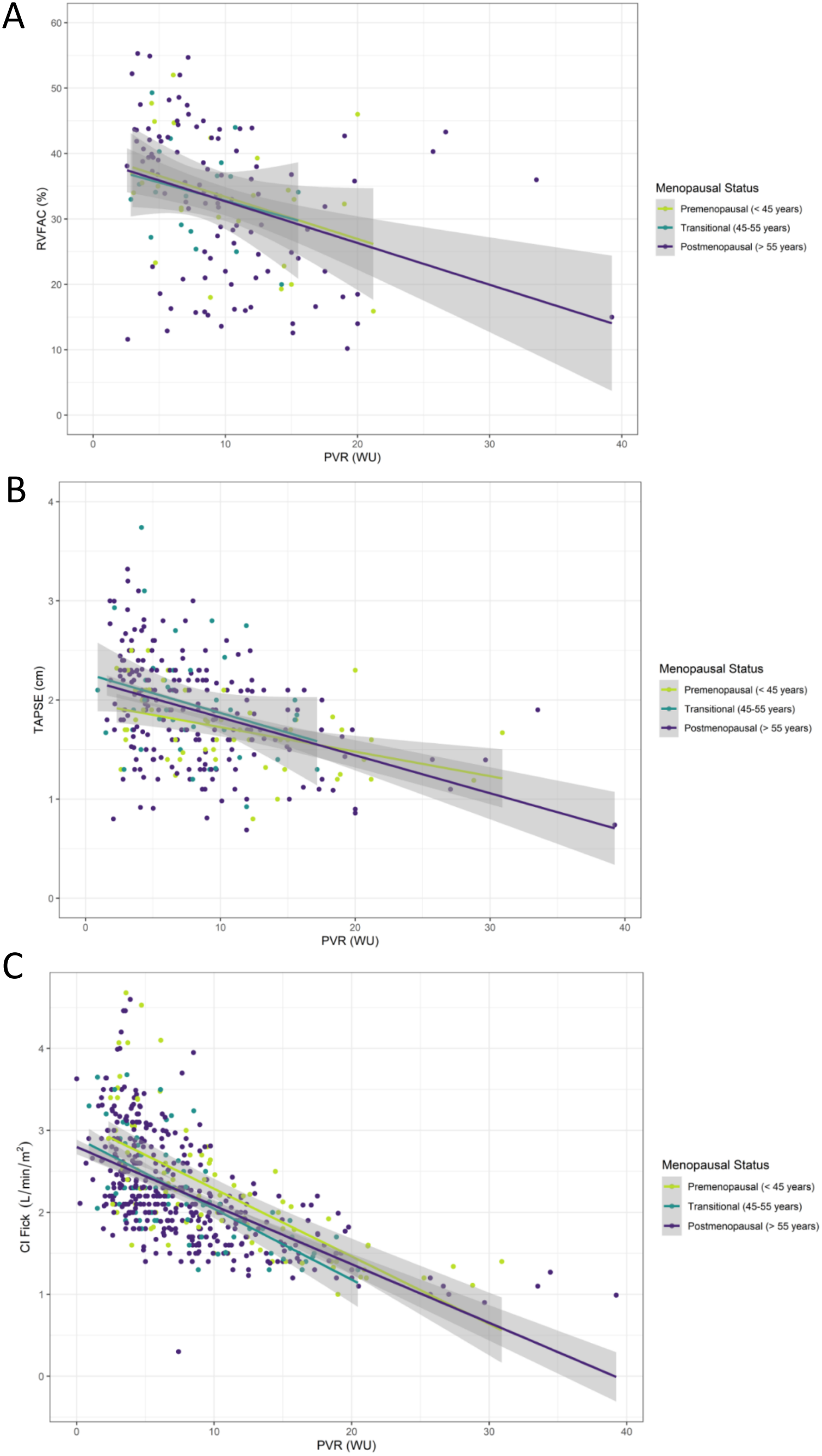
Age-based menopausal status-specific relationships between PVR and RV function in mixed PH cohort. **A:** Scatterplot with unadjusted regression lines and 95% confidence bands depicting the relationship between PVR and RVFAC. Higher PVR was associated with reduced RVFAC in all females. **B:** Scatterplot with unadjusted regression lines and 95% confidence bands demonstrating the association between PVR and TAPSE in females with different menopausal status. Higher PVR was associated with lower TAPSE in all females. **C:** Scatterplot with unadjusted regression lines and 95% confidence bands showing the association between PVR and CI. Higher PVR was associated with lower CI in all females.

**Suppl. Figure 3.**
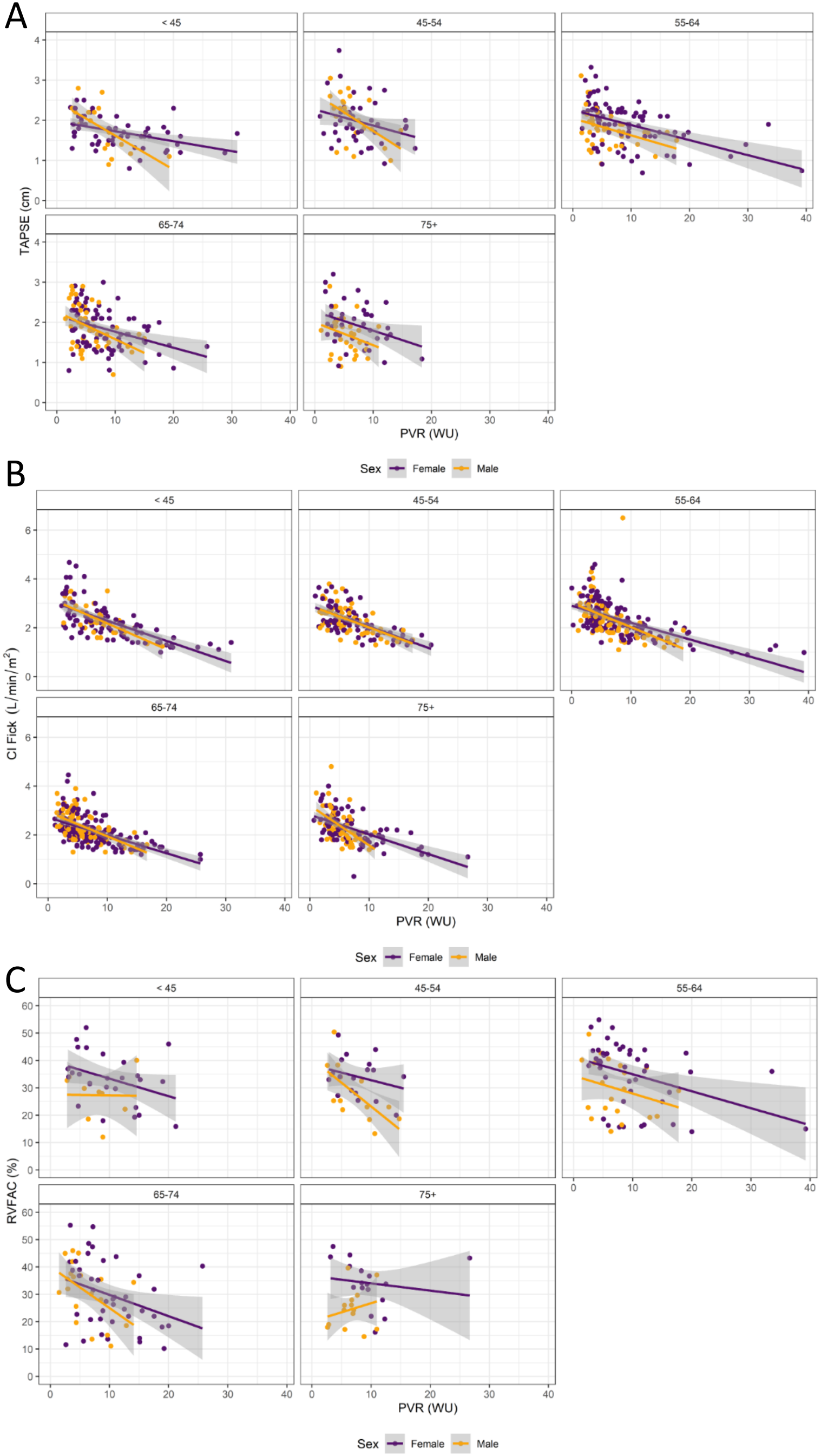
Sex-specific relationships between PVR and RV function in age groups. **A:** Scatterplot with unadjusted regression lines and 95% confidence bands demonstrating the association between PVR and TAPSE in females and males in different age groups. **B:** Scatterplot with unadjusted regression lines and 95% confidence bands showing the association between PVR and CI. **C:** Scatterplot with unadjusted regression lines and 95% confidence bands depicting the relationship between PVR and RVFAC.

